# Perinatal Depression as a Distinct Genetic Entity: exploration of genetic architecture, pathways and polygenic prediction independent of major depression in females

**DOI:** 10.64898/2026.12.04.26368182

**Authors:** Mina Shahisavandi, Adriana P.C. Hermans, Manon H J Hillegers, Charlotte A.M. Cecil, Alexander Neumann

## Abstract

**Background:** While perinatal depression is mainly defined as a subtype of major depressive disorder (MDD), its onset alongside perinatal hormonal, immune, and psychological fluctuations raises questions about its distinct psychopathology. We aimed to disentangle the genetic liability unique to perinatal depression from that shared with MDD, characterize its genetic architecture and polygenic pathways, and develop a perinatal-specific polygenic score (PGS).

**Methods:** We used GWAS summary statistics for postpartum depression (PPD) and a female stratified MDD GWAS to characterize genome-wide genetic overlap between PPD and MDD by link-age disequilibrium score regression (LDSC) and MiXeR. Genomic structural equation modelling (gSEM) partitioned PPD into ’MDD shared’ and ’PPD unique’ genetic factors linked to individual SNPs. Tissue and biological pathway enrichment analyses were performed for each factor. Finally, PGS derived from these factors were evaluated in the Generation R Study (N=4370 mothers) to predict maternal depressive symptom trajectories in the perinatal period.

**Results:** Using MiXeR we found less extensive overlap between PPD and MDD_female_ (rg = 0.81; Dice = 79.1%) compared to LDSC (rg=0.99), with about 34.6% of variants estimated to be PPD specific. The PPD_unique_ factor was genome-wide significantly associated with the SNP rs11176810 (12:68017195:C >T, p = 4.21 × 10⁻⁸) and enriched in immune related pathways. A PGS for PPD_unique_ provided additional explanatory value beyond the MDD_shared_ PGS.

**Conclusion:** PND genetics overlap with MDD but also display distinct genetic and biological features, suggesting a partially independent etiology and highlighting the need for PND-specific genetic research, risk prediction, and targeted treatment development.

## Introduction

Perinatal depression (PND) is a mood disorder occurring during pregnancy (prenatal depression) or after giving birth (postpartum depression, PPD), with potential adverse effects for both maternal health and child development (1–4). While PND is often recognized as a subtype of major depressive disorder (MDD), its onset during the perinatal period raises the question of whether it reflects the same underlying biological mechanisms as MDD or represents a partially distinct entity with diverging symptom severity, heritability, and hormonal contributions (5).

Regarding etiology, the causes of PND may lie in the interplay between genetic susceptibility, psychosocial stressors related to pregnancy and parenthood, as well as perinatal biological changes, including hormonal and immune system fluctuations (6). These changes involve multiple interconnected systems, such as thyroid function, stress regulation, lactation related hormones, and immune function, and dysregulation of these systems may contribute to PND (7, 8).

While the unique psychosocial and biological environment associated with pregnancy likely contributes to distinct psychopathology, it is poorly understood if and how the genetic predisposition to PND differs from MDD. On the one hand, PND may arise through a combination of a general predisposition for MDD coinciding with the unique challenges of pregnancy and early parenthood, which may lead to distinct presentation regarding timing and symptoms (e.g. higher prevalence of anxiety and anhedonia) despite a general genetic predisposition to depression at any period (9). An alternative hypothesis is that genetic variants exist which specifically increase the risk for PND without affecting probability of depression outside the perinatal period. Current family-based genetic studies provide support for both hypotheses. A large family-based study provided strong evidence for a genetic contribution to PND, estimating heritability at 54% in twin analyses and 44% in sibling analyses. Within the same sibling cohort, the heritability of non-perinatal depression was lower (32%), suggesting that genetic factors play a greater role in PND than in non-perinatal depression. Furthermore, approximately one third of the genetic variance was found to be unique to PND, while the remaining two thirds was shared with non-perinatal depression (10). These findings indicate that PND is influenced by both genetic factors shared with MDD and genetic factors that are specific to the perinatal period.

At the molecular level, candidate gene studies have implicated variants involved in stress regulation, neurotransmission, and hormone signaling, particularly estrogen related genes (11–15), although these findings have shown limited reproducibility (16, 17). Recently, the first multi-cohort genome-wide association study (GWAS) of PPD (18) found a substantial SNP heritability with a very high genetic correlation with MDD (rg=0.95) (19). However, no genome-wide significant loci were identified and distinguishing to which degree these molecular studies estimate genetic effects specific to the perinatal period as opposed to depression in general presents a challenge. For instance, the GWAS did not distinguish between participants who developed depressive symptoms during the perinatal period for the first time, or who had existing history of MDD, which can suggest a recurring MDD episode as opposed to PND. In summary, it is uncertain to which degree PND and MDD genetics are shared – with family and molecular studies providing different estimates – and which genetic variants are specifically implicated for PND. Identifying these molecular pathways could improve understanding the etiology and assisting development of accurate risk prediction , prevention strategies, and targeted treatments for PND.

Emerging bioinformatic methodologies offer novel opportunities to explore the genetic relationship between traits and characterization of trait-specific effects. E.g. MiXeR quantifies the number of causal SNPs unique to and shared between traits (20). Additionally, approaches like GWAS by subtraction, implemented through genomic structural equation modelling (gSEM), allow for the partitioning of shared versus trait specific genetic signals on a SNP level (21). This information can then be used to create trait-specific polygenic risk scores (PGS), which can serve as validation of gSEM models and importantly could have clinical utility in providing detailed prediction and discrimination of different depression subtypes (22).

In the present study, we aimed to comprehensively characterize the shared and unique genetic architecture of PND and MDD in females (MDD_female_). For this purpose we leveraged a recent sex-stratified GWAS to ensure that potential PND-specific association do not merely represent female-specific genetic effects, as PND is a female specific disorder (23). Specifically, we (i) estimated SNP-based heritability and genetic correlation using linkage disequilibrium score regression (LDSC), and MiXeR models; (ii) decomposed shared and trait-specific latent genetic components using a gSEM framework and estimated their SNP association; and (iii) investigated biological annotation, tissue enrichment, and gene-level associations for shared and unique signals. Finally, (iv) we used the shared and unique PND genetic components obtained from the GWAS via gSEM to develop corresponding PGSs in a prospective birth cohort study -the Generation R Study (GenR) - with 4370 genotyped mothers mothers assessed for perinatal depression during pregnancy, 2 and 6 months postpartum, and maternal depression 36 months after childbirth. We then estimated the predictive utility and temporal dynamics of the PND-specific PGS across the perinatal period, including stratified analyses by depression history. Through this integrative approach, we aim to clarify whether PND represents primarily a manifestation of general depression liability or whether it is characterized by distinct, time-dependent genetic influences.

## Methods and materials

### Heritability estimation and genetic correlations

SNP based heritability (*h²*) and genetic correlations (rg) were estimated for MDD_female_ and PPD using LDSC (v1.0.1) with default settings (24, 25). Analyses were conducted using precomputed LD scores and regression weights derived from the HapMap3 reference panel. The information regarding the GWAS summary statistics and quality controls can be find the in supplementary method section.

### MiXeR univariate and bivariate analysis

The polygenicity overlap between PPD and MDD_female_ was evaluated using MiXeR 2.2.1 in Python 3.13.1. First, univariate MiXeR models were fitted for each trait to estimate polygenicity (π and estimated number of causal SNP), discoverability (σ², the variance of effect sizes across causal variants) (26), and SNP heritability. Next, bivariate MiXeR models were applied to estimate genetic correlation, the Dice overlap coefficient (the proportion of the combined polygenic architecture), and the numbers of shared and trait-specific causal variants reported based on default settings between PPD and MDD_female_. LD was modeled using the 1000 Genomes Project Phase 3 European reference panel provided by the MiXeR GitHub page (27), restricting analyses to SNPs present in the reference.

### GWAS By Subtraction using gSEM

Next, we investigated the shared versus specific genetic architecture of PPD relative to MDD_female_ at the SNP level. To achieve this, we performed a GWAS-by-subtraction analysis using gSEM as described by Demange et al. (28). The model regressed MDD_female_ and PPD status on two latent variables: an MDD_shared_ factor representing genetic effect shared between MDD_female_ and PPD and a PPD_unique_ factor, representing genetic effects specific to PPD. Each SNP predicted these two latent variables which allows for two paths of association with PPD for each SNP: a shared path mediated by the MDD_shared_ factor and a specific path representing genetic influence unique to PPD (PPD_unique_) (**Figure 1**). We specified that MDD_shared_ and PPD_unique_ factors are uncorrelated consistent with PPD_unique_ meaning to represent genetic effects independent of MDD. The effective sample size of the unique and shared factor GWAS was estimated using adopted effect sample size calculation suggested by Demange et al. (2021).

**Figure 1.**
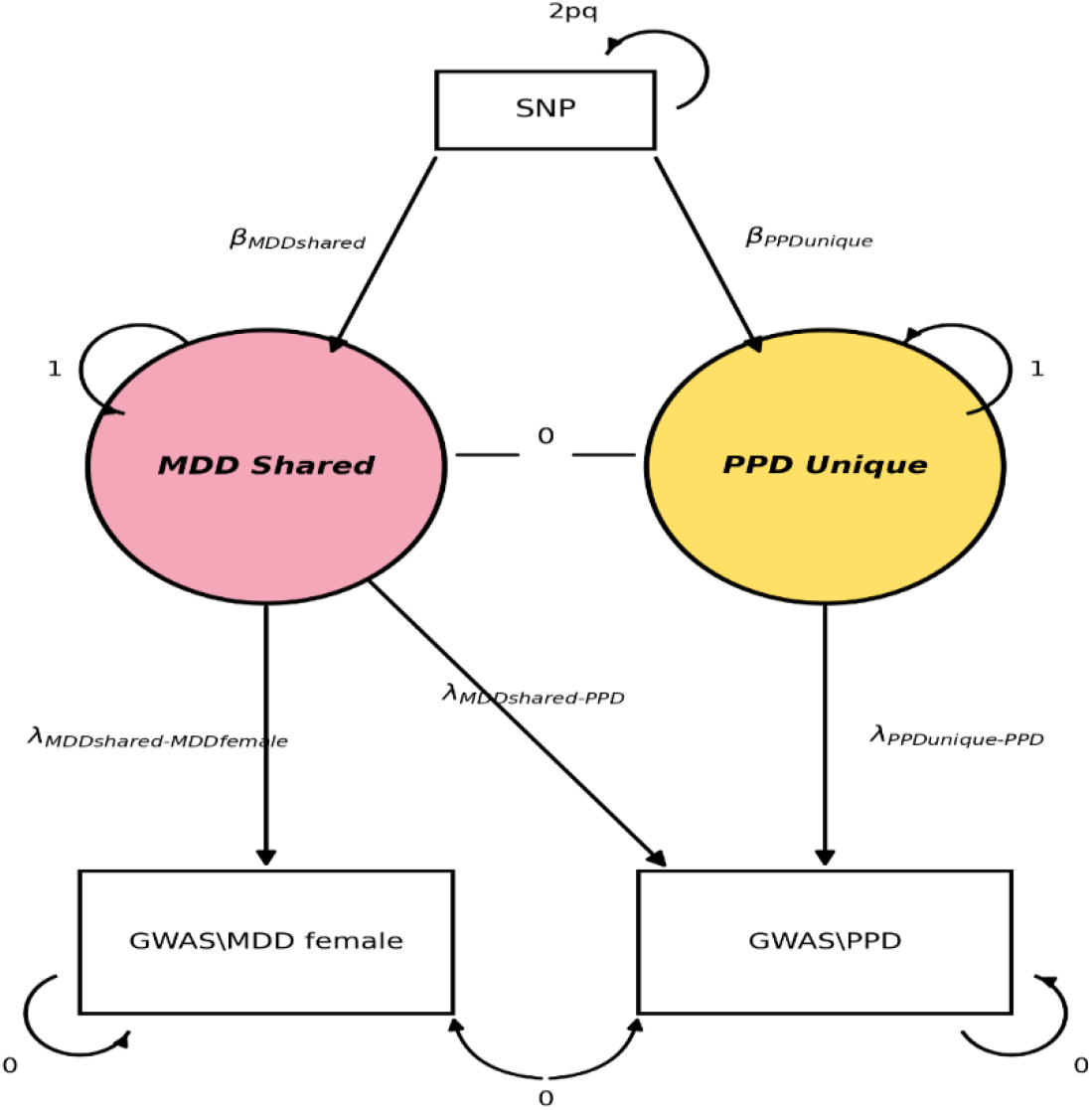
Genomic Structural Equation Model (Genomic SEM) path diagram decomposing shared and unique genetic components of MDD and PPD. Path diagram showing the Genomic SEM used to derive MDD-shared and PPD-unique latent genetic factors. Rectangles represent observed variables (MDD female – PPD); circles represent latent factors. A single common SNP predictor (top) loads onto both latent factors via standardised SNP effects (β), with fixed SNP variance. The MDD-shared factor (pink) captures genetic variance common to both major depressive disorder and postpartum depression, loading onto the female MDD GWAS (λMDDshared–MDDfemale) and the PPD GWAS (λMDDshared–PPD). The PPD-unique factor (yellow) captures genetic variance specific to PPD after partialling out the shared MDD component, loading exclusively onto the PPD GWAS (λPPDunique–PPD). The covariance between the two latent factors is constrained to zero (0), ensuring clean separation of shared and unique genetic signals. Residual variances of the observed GWAS indicators are fixed to zero. Factor variances are fixed to one for identification.

### Polygenic score calculation

To validate the latent constructs and assess the predictive performance of the PPD_unique_ and MDD_shared_ GWAS factors in GenR we used the gSEM-derived SNP associations for calculating weights using SBayesRC pipeline in PGS analyses and compared them to PGSs based on the original PPD and MDD GWAS(29). The information regarding the Generation R genome data and quality controls can be find the in supplementary method section.

### Linear mixed model

To estimate how the PGSs predict depressive symptoms across the perinatal period in 4370 mothers of GenR study , we fitted linear mixed models (LMM) with a random intercept on the participant level to account for the repeated measurements collected over time. The information regarding the participants and maternal depressive symptom assessment can be find in supplementary method. The time variable was treated as a categorical factor, using the prenatal period as the reference level and with an indicator for time points of 2, 6 and 36 months. All models shared the same set of following covariates as fixed effects: maternal age at time of giving birth, years of mother’s education and 10 genetic principal components (PCs). **Table 1** provides details regarding the models specified in this analysis. The main predictors are either the PGS derived from the gSEM model representing the genetic predisposition for the MDD_shared_ and PPD_unique_ factors, or derived directly from the original MDD_female_ and PPD for comparison. PGS predictors for MDD and PPD are mutually adjusted for each other to estimate their independent associations (either MDD_shared_ + PPD_unique_ or MDD_female_ + PPD) (Models 7–13), however, for comparison, single-PGS models are also presented (Models 1–6). PGS effects were modeled either as a single estimate for depressive symptoms across the whole perinatal period (Model 7,8), or were allowed to vary for each pre- and postpartum assessment by including interactions between PGS and time point (Model 11, 12). In secondary models, we also additionally adjusted for prior depression history (yes versus no) (Models 9,10,13). As a sensitivity analysis, we reran models stratified by mothers with a history of depression and mothers without history of depression.

**Table 1.** Overview of Linear Mixed Models Examining the Association Between Polygenic Risk Scores and Perinatal Depressive Symptoms.

| Model | PRS specification | Time | PRS×time | History depression | PRS variables |
|---|---|---|---|---|---|
| model1 | Single PRS (GSEM) | No | No | No | MDD<sub>Shared</sub> |
| model2 | Single PRS (GSEM) | No | No | No | PPD<sub>Unique</sub> |
| model3 | Single PRS (Original) | No | No | No | MDD female |
| model4 | Single PRS (Original) | No | No | No | PPD |
| model5 | Single PRS (GSEM) + time | Yes | No | No | MDD<sub>Shared</sub> |
| model6 | Single PRS (GSEM) + time | Yes | No | No | PPD<sub>Unique</sub> |
| model7 | Two PRS (GSEM) + time | Yes | No | No | MDD<sub>Shared</sub> + PPD<sub>Unique</sub> |
| model8 | Two PRS (Original) + time | Yes | No | No | MDD female + PPD |
| model9 | Two PRS (GSEM) + time + history | Yes | No | Yes | MDD<sub>Shared</sub> + PPD<sub>Unique</sub> |
| model10 | Two PRS (Original) + time + history | Yes | No | Yes | MDD female + PPD |
| model11 | Two PRS (GSEM) + time + PRS×time | Yes | Yes | No | MDD<sub>Shared</sub> + PPD<sub>Unique</sub> |
| model12 | Two PRS (Original) + time + PRS×time | Yes | Yes | No | MDD female + PPD |
| model13 | Two PRS (GSEM) + time + PRS×time + history | Yes | Yes | Yes | MDD<sub>Shared</sub> + PPD<sub>Unique</sub> |

All models included a random intercept to account for individual variability in baseline depressive symptoms across time points. Fixed effects varied across models and included combinations of polygenic risk scores (PRS), time (treated as a categorical variable with the perinatal period as the reference category), and their interaction terms. All models were adjusted for maternal age, years of education, 10 principal components (PCs), and history of depression prior to pregnancy (binary: yes/no). Continuous predictors, including PRS and covariates, were standardized (mean = 0, SD = 1). Stratified analyses were conducted by history of depression to compare selected models (Models 7, 8, 11, and 12) between groups.

In all models, PRSs were z-score standardized (mean = 0, SD = 1). The models were fit using lme4 2.0.6 and lmerTest 3.2.1 in R 4.5.1.

## Results

### Global genetic architecture

PPD and MDD_female_ showed similar SNP-based heritability estimates using LD score regression. The observed-scale heritability estimates were 0.068 (SE=±0.009) and 0.069 (± 0.003), with the liability-scale heritability estimates being 0.118 (± 0.014) and 0.094 (± 0.004), respectively, assuming population prevalence of MDD_female_= 21% and PPD=18% (30, 31). The genetic correlation between the two traits was high at 0.99 (± 0.053), indicating near-perfect genetic correlations **Table S2,S3**.

### Genetic overlap between MDD female and PPD

Univariate MiXeR analysis indicated lower polygenicity for PPD than MDD_female_ (PPD: π = 0.00336, causal variants = 33,630 SNPs; MDD_female_ : π = 0.00514, causal variants = 51,402 SNPs), but higher discoverability (PPD: σ²β = 1.45×10⁻⁵; MDD _female_: σ²β = 7.15×10⁻⁶) and higher SNP-heritability (PPD: *h²* = 0.101; MDD_female_: *h²* = 0.076) for PPD relative to MDD_female_ (**Table S4).** In bivariate MiXeR analysis, PPD and MDD_female_ showed a genetic correlation of 0.81 with a Dice coefficient of 79.1%. Specifically, the model estimated that approximately 10,700 causal variants were shared between the traits, representing 65.4% of variants influencing PPD and ∼100% of variants influencing MDD_female_. In addition, approximately 5,700 variants (34.6%) were estimated to be PPD specific, but no SNP were estimated to be unique to MDD_female_ **Table S5 and (Fig 2**).

### GWAS by subtraction

**Figure 2.**
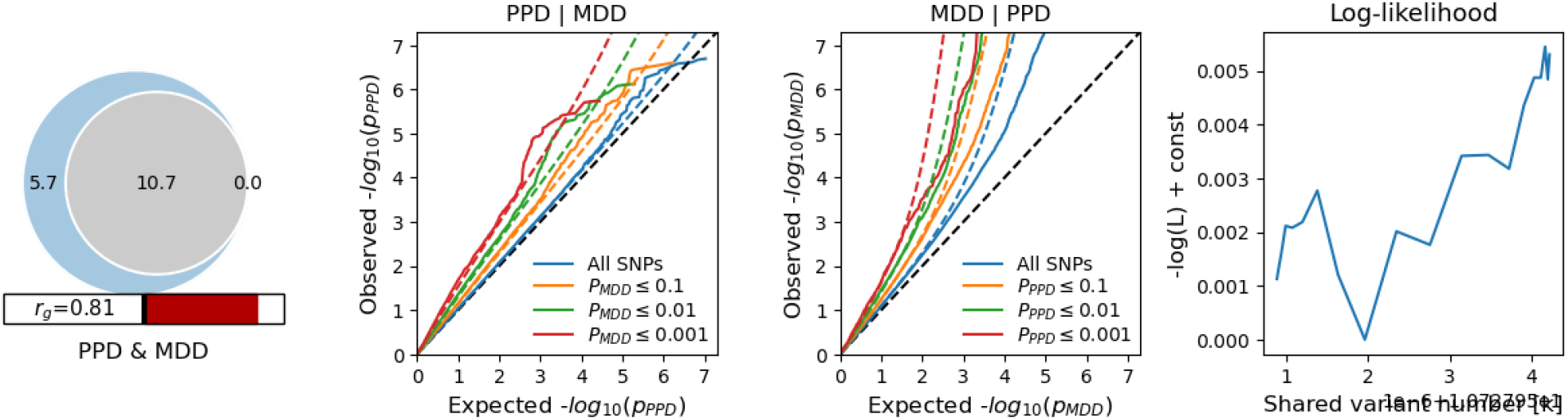
Shared genetic architecture between postpartum depression (PPD) and major depressive disorder in females (MDD female) *First graph from left* Venn diagram showing the proportion of causal SNP unique to PPD (5.7 K), shared between PPD and MDD female (10.7K), and unique to MDD female (0.0), with a genetic correlation of *r*g = 0.81. *Second graph from left* Quantile–quantile (QQ) plot of observed versus expected –log₁₀ p-values for PPD association statistics, stratified by MDD female significance thresholds (*P*MDD ≤ 0.1, 0.01, and 0.001), demonstrating strong pleiotropic enrichment between PPD and MDD. *(C)* QQ plot of observed versus expected –log₁₀ p-values for MDD association statistics, stratified by PPD significance thresholds (*P*PPD ≤ 0.1, 0.01, and 0.001), showing similar enrichment of MDD signals among SNPs with stronger PPD associations, confirming strong pleiotropic enrichment. In both QQ plots, the black dashed line represents the null expectation under no association. *Third graph from left* Profile log-likelihood (–log[L] + constant) as a function of the number of shared causal variants, used to estimate the optimal number of shared genetic variants underlying the PPD–MDD genetic overlap.

The shared latent genetic factor (MDD_shared_) accounted for approximately 98.6% of the genetic variance in PPD (standardized λ= 0.99, raw **λ**= 0.29, (±0.015), *p* <0.001). Using LD score regression, we estimated the SNP heritability of MDD_shared_ to be *h²* = 0.11 (± 0.0049) on the observed scale. In contrast, the PPD_unique_ factor showed a low trait-specific genetic component (PPD _unique_ standardized **λ** = 0.12, raw **λ**= 0.04(± 0.15), *p* = 0.808) and had a near-zero SNP-heritability estimate (*h²* = 0.004 (± 0.013), observed scale) **Table S2,S6**.

The GWAS-by-subtraction analysis identified one genome-wide significant SNP (rs11176810; 12:68017195:C >T, β = -1.512, SE=0.27, *p* = 4.21 × 10⁻⁸) related to the PPD_unique_ factor, the replication of this SNP across perinatal period in mothers of GenR was discussed in supplementary result section. In contrast, the MDD_shared_ factor revealed 25 independent genome-wide significant lead SNPs following fine-mapping using the FUMA pipeline (Supplementary **Table S7,S8,S9,S10**). See Fig 3 for Manhattan plots.

**Figure 3.**
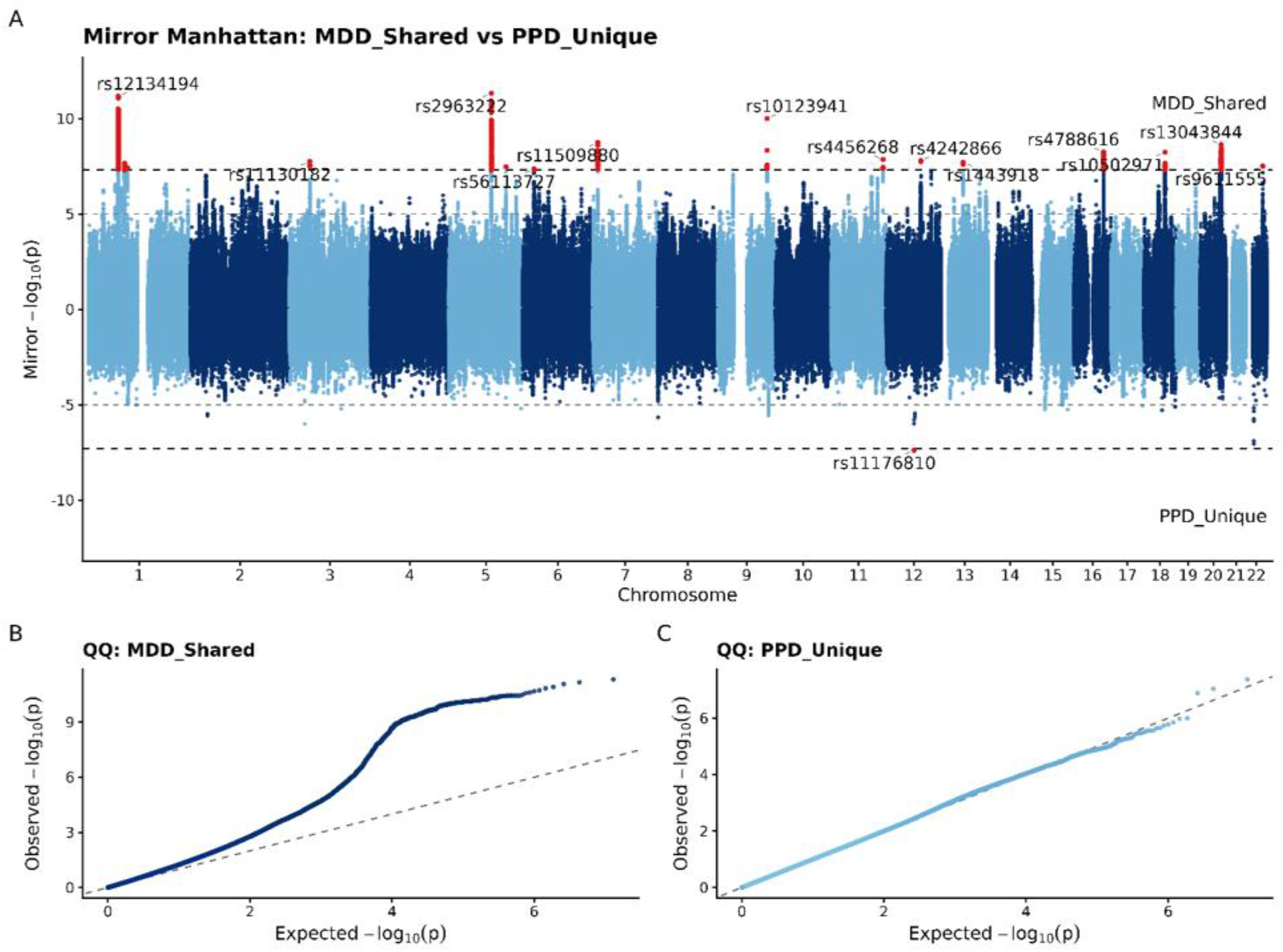
Genome-wide association results for MDD _shared_ and PPD _unique_ genetic components. (A) Mirror Manhattan plot displaying genome wide association for the MDD _shared_ (upper, dark blue) and PPD _unique_ (lower, light blue) GWAS factors across all autosomal chromosomes. The y-axis reflects –log₁₀(p) plotted in opposing directions for each component. Dashed horizontal lines show the genome-wide significance threshold (P < 5 × 10⁻⁸). Lead SNPs reaching this threshold are annotated with their rsIDs are highlighted in red ;representing the most significant loci. (B) Quantile–quantile (QQ) plot of observed versus expected –log₁₀ p-values for the MDD _shared_ GWAS. (C) QQ plot of observed versus expected –log₁₀ p-values for the PPD _unique_ GWAS.

MAGMA gene-based analysis identified no genes significantly associated with PPD_unique_ after Bonferroni correction, whereas multiple genes were identified for MDD_shared_ (**Fig 4**). Gene set analysis revealed significant enrichment of suggestive PPD_unique_ genes in TNF (β =0.49, SE=0.10, FDR _p_=0.006) and death receptor signaling pathways (β =0.32, SE=0.068, FDR _p_=0.006). No pathways reached statistical significance for MDD_shared_ genes, with the strongest signal observed for axon-related neuronal pathways (**Fig 5**,Table **S15,S16**). Further results regarding functional annotations and tissue expression can be find in supplement results.

**Figure 4.**
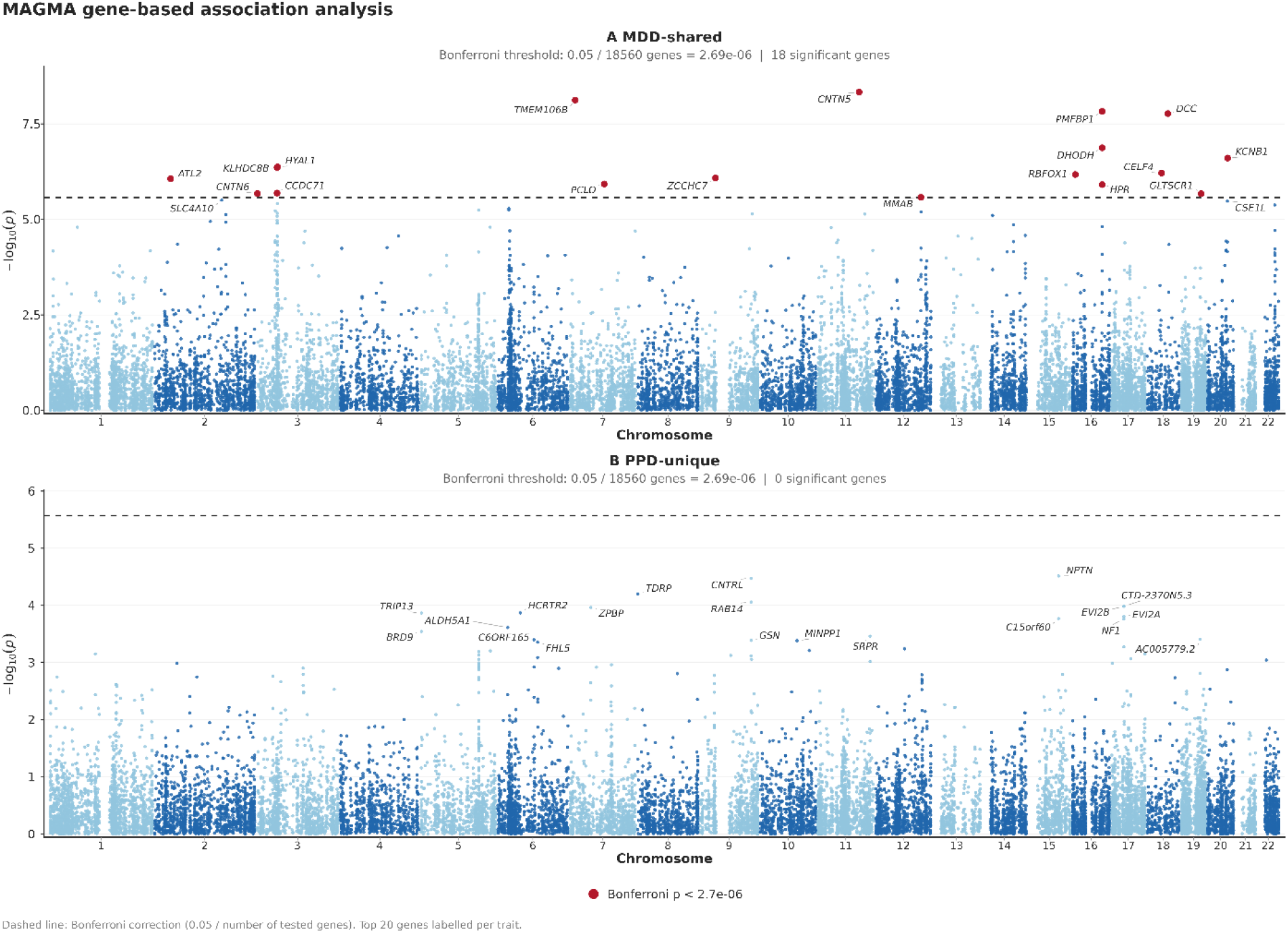
MAGMA gene-based association analysis for MDD-shared and PPD-unique genetic components. (A) Manhattan plot of MAGMA gene-based association statistics for the MDD _shared_ GWAS across 18,560 tested genes. The dashed horizontal line indicates the Bonferroni-corrected significance threshold (P < 2.69 × 10⁻⁶; 0.05/18,560). (B) Manhattan plot of MAGMA gene-based association statistics for the PPD _unique_ GWAS across 18,560 tested genes. The dashed horizontal line indicates the Bonferroni-corrected significance threshold (P < 2.69 × 10⁻⁶; 0.05/18,560).

**Figure 5.**
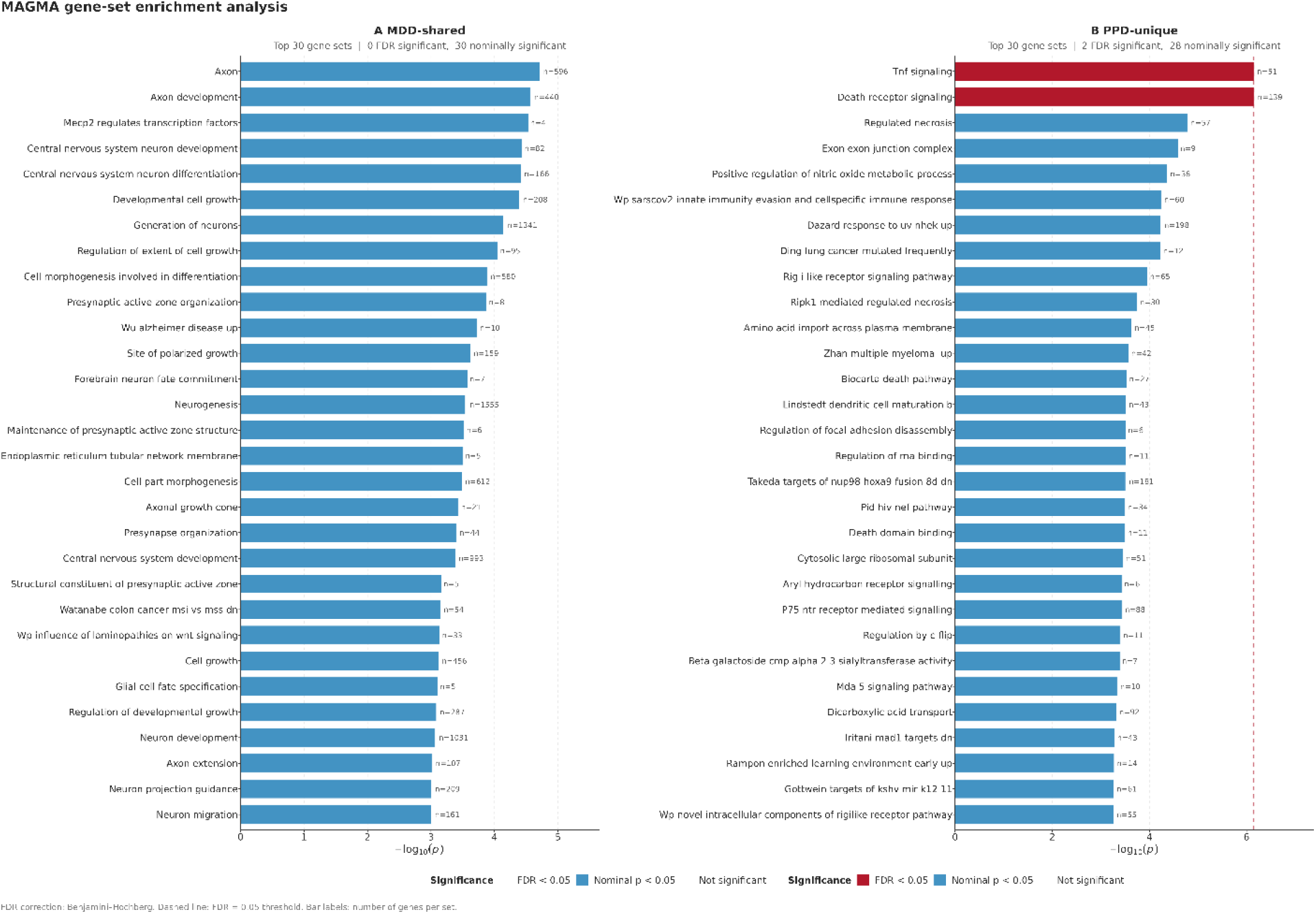
MAGMA gene-set enrichment analysis for MDD shared and PPD unique genetic components. (A) Horizontal bar chart displaying the top 30 gene sets for the MDD _shared_ GWAS, ranked by –log₁₀(p). No gene sets reached FDR significance; all 30 displayed sets were nominally significant (P < 0.05, light blue). (B) Horizontal bar chart displaying the top 30 gene sets for the PPD _unique_ GWAS. Two gene sets reached FDR significance (PFDR < 0.05, red): TNF signalling and death receptor signalling.

### Polygenic risk score prediction

The results regarding PGS prediction across the whole perianal period was discussed in detail in supplementary result section (**FigS3, Table S18**).

### PGS predicting depressive symptoms at specific time points

Allowing genetic effects to vary over time consistently revealed a non-linear pattern for both models based on gSEM estimates as well as the original GWAS. We observed that predicted symptoms increased from pregnancy to a peak at 6 months postpartum and then declined by 36 months after birth (**Fig 6A**) irrespective of genetic predisposition. In the gSEM model (Model 11), both the MDD_shared_ (β = 0.026, SE=0.006, p < 0.001) and PPD_unique_ (β = 0.018, SE=0.006, p = 0.005) PGS were significantly associated with symptoms during pregnancy; these effects reduced slightly at 2 months and remained stable until month 6, however these changes were not statistically significant. Moreover, at 36 months after birth, time interactions with both MDD_shared_ and PPD_unique_ were significant, reflecting a change in PGS associations compared to effects during pregnancy (MDD_shared_ × 36 m, β = -0.023, SE=0.007 p =0.002; PPD_unique_ × 36 m, β = -0.016, SE=0.007 p =0.031). In summary, genetic liability was most predictive during the prenatal period and diminished by three years after birth. The original GWAS model (Model 12) showed no significant pregnancy or interaction effects for the original PPD PGS, suggesting a weaker perinatal-specific signal than PPD_unique_. The MDD_female_ PGS was predictive of prenatal symptoms (β =0.033, SE=0.007, p<0.001), showed attenuated effects by the 6^th^ month (× 6 m, β = -0.016, SE=0.008 p =0.043), which further decreased by 36 months ( × 36 m, β = -0.030, SE=0.008, p < 0.001 **Fig S3, Fig 6A**).

**Figure 6.**
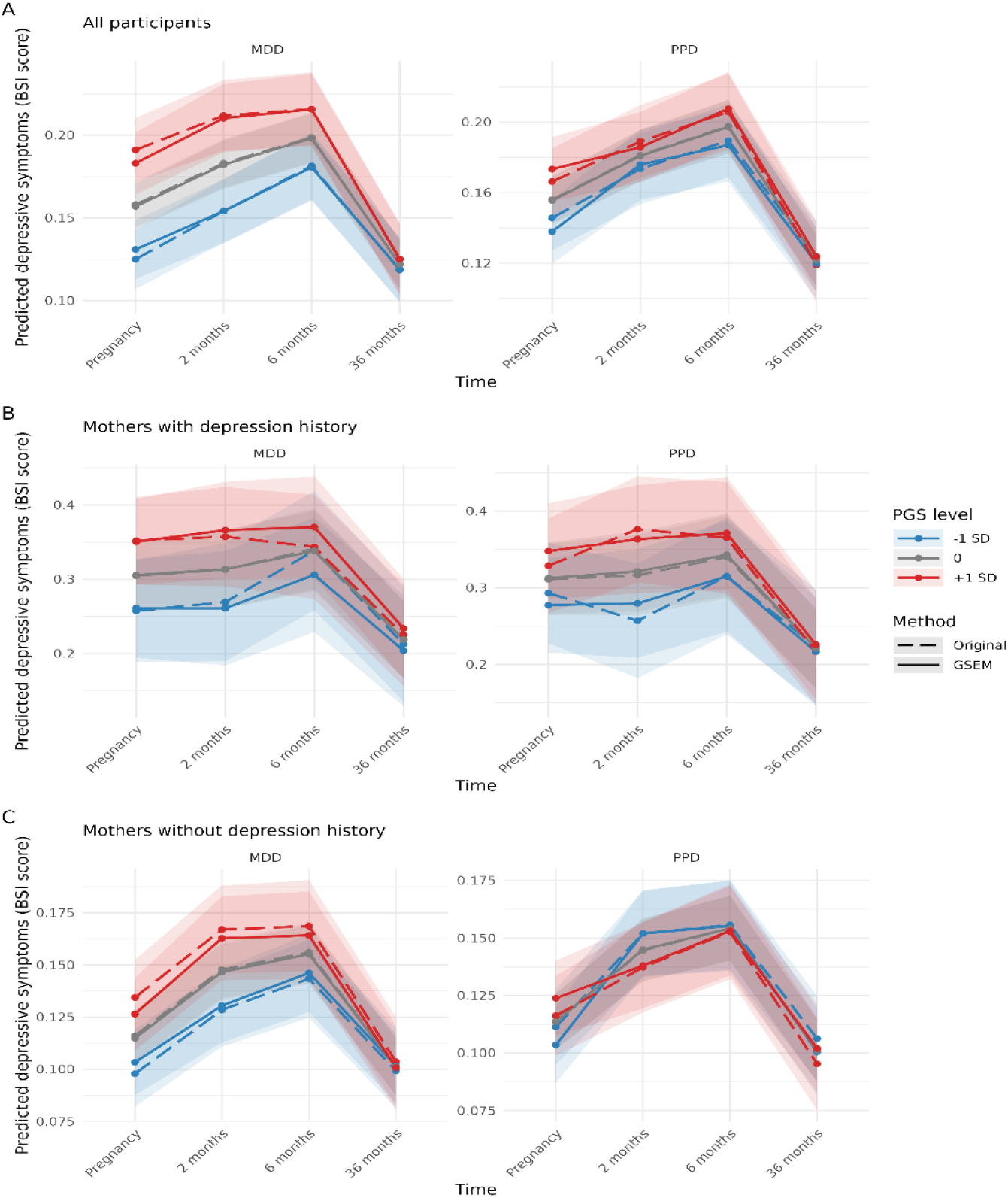
Time varying effect of polygenic risk score on perinatal depressive symptoms. Predicted trajectories of depressive symptom scores (BSI) across four perinatal assessment points (pregnancy, 2 months, 6 months, and 36 months postpartum) derived from linear mixed models including PRS × time interaction terms. Each panel displays trajectories for high (+1SD, red lines) and low (−1SD blue lines) polygenic risk score groups and mean genetic predispositions (0SD grey lines). Lines and ribbons represent GSEM-derived PRS (MDD-shared and PPD-unique components); dashed lines and ribbons represent original PRS. Shaded ribbons indicate 95% confidence intervals. (A) Predicted trajectories across the full sample (psychiatric history not stratified).MDD female PRS , MDD shared PRS , PPD unique PRS showed significant effect on baseline. Significant PRS × time interactions were observed for MDD female PRS at 6 months and at 36 months postpartum, and for PPD unique PRS at 36 months. (B) Predicted trajectories in mothers with a psychiatric history. Significant baseline effects observed for MDD shared PRS and MDD female PRS. No significant PRS × time interactions were detected in this subgroup, and trajectories showed wider confidence intervals reflecting reduced precision. (C) Predicted trajectories in mothers without a psychiatric history. Significant baseline effect observed for MDD shared PRS and MDD female PRS A significant PRS × time interaction was observed for the MDD female PRS at 36 months and for the PPD unique PRS at 2 months postpartum.

### PGS predicting depressive symptoms in the perinatal period accounting/controlling for depression history

Accounting for a history of depression before pregnancy increased the marginal R² from 0.08 to 0.12, highlighting prior depression as a strong independent predictor. Despite this improvement in model fit, the direction of the PGS effects and the effect estimates of the MDD_shared_ PGS and PPD_unique_ PGS remained nearly unchanged. In the history stratified analysis (**Fig 6B, C; Tables S19–S20**), the perinatal PPD_unique_ × time effect reached significance at (prenatal vs. 2 months) (β = -0.017,SE=0.007, p =0.013) only among women with no prior depression, suggesting that the difference between this postnatal protective effect is significantly different from the risk association during pregnancy, however, compared to the null, the PGS effect is negligeable.

## Discussion

In this study, we aimed to better understand the genetic architecture of PPD and identify its unique characteristics compared to MDD_female_. We applied multiple bioinformatics tools and analysis steps using GWAS summary statistics of PPD and MDD_female_, further validating findings with individual-level data from GenR. We found that the majority of PPD genetic liability is shared with MDD, while a smaller but distinguishable PPD specific genetic liability carries a different biological signature and has a time dependent effect on perinatal symptoms.

Looking at the global genetic architecture, PPD and MDD_female_ were almost indistinguishable using the traditional LDSC method: observed scale SNP heritability was near-identical (6.8% and 6.9%), and the LDSC genetic correlation approached one. However, bivariate MiXeR showed a less extensive overlap with about two thirds (65.4%) of variants shared with MDD_female_ and approximately one third of variants (34.6%) estimated to be PPD specific. In contrast, the MDD SNP set almost entirely nested within PPD and no SNPs are estimated to be MDD specific.

The discrepant results between LDSC and MiXeR could reflect capture of different aspects of genetic architecture. LDSC estimates the genome-wide correlation of SNP effect sizes (24) and can produce a correlation close to 1 when shared variants have highly concordant effects, regardless of the total number of variants influencing each trait. In contrast, MiXeR estimates the number of causal variants underlying each trait and separates them into shared and trait specific components (27). Therefore, a near 1 genetic correlation alongside incomplete MiXeR overlap suggests that the variants shared between PPD and MDD exert highly similar effects, while an additional subset of variants contributes uniquely to PPD. The MiXeR estimate converges well with a previous twin study estimating that 1/3 of genetic effects are unique to PPD (10). Moreover, the absence of MDD specific causal SNPs is biologically plausible, as a genetic variant that increases the risk of depression generally but has no effect during the perinatal period seems unlikely. This suggests that most genetic variants associated with MDD also contribute to PPD. The PPD specific SNP sets may instead reflect variants that act only in the perinatal context, hypothetically by influencing or responding to different psychosocial, biological and hormonal changes during and after pregnancy.

To identify individual SNPs and loci specific to PPD versus shared with MDD, we next used gSEM to separate the PPD GWAS into a MDD_shared_ genetic factor and a PPD_unique_ genetic factor. After fine-mapping, the MDD_shared_ factor yielded 25 independent genome-wide significant loci. Based on gene-level analysis we identified four genes associated with MDD_shared,_ *TMEM106B, CNTN5, PMFBP1* and *DCC* respectively, linked to lysosomal and neurodegenerative biology, neurodevelopmental cross-disorder risk, reproductive function, and the netrin-1 receptor involved in axon guidance (32–36). Among these genes, *DCC* and *TMEM106B* are well-established genes that reached genome-wide significance in a large GWAS meta-analysis of depression (37, 38). *CNTN5* has also shown suggestive associations with neuroticism at rs10790767 (p = 2.43 × 10⁻⁷)(39). The appearance of *PMFBP1*, a gene involved in spermiogenesis, in a female-specific condition is unexpected and may reflect pleiotropy or a statistical artefact rather than a clear biological signal (34). None of these genes have been reported previously as PPD related genes. At the tissue pathway level, MDD_shared_ SNPs were enriched for gene expression in the hypothalamus, cerebellum, cortex, hippocampus, and amygdala. These regions have established roles in stress reactivity, emotional processing, and mood regulation, and have been implicated in depression and PPD. In particular, hypothalamic involvement is consistent with dysregulation of the HPA-axis following postpartum hormonal changes (7, 40), while alterations in hippocampal, amygdala, cortical, and cerebellar networks have been linked to emotional regulation and depression (41–45). Together, these findings suggest that the biological pathways shared with MDD map onto brain systems involved in mood and stress regulation.

One SNP was genome-wide significant in relation to PPD_unique_ (rs11176810). This intergenic variant was one of the suggestive top hits in the original PPD GWAS, potentially demonstrating that a more precise and specific outcome definition, as applied in this study, can help identify PPD specific variants. However, replication attempts in GenR were mixed, with a positive finding only in stratified analysis in women without history of depression. Here, the SNP associated with depressive symptoms six months postpartum in the expected direction. This SNP may therefore be relevant for incidental postpartum depression, but given the highly context-specific results, this finding should be interpreted with caution and requires further replication in independent cohorts. No genes survived multiple testing correction in the gene level analysis, with *CNTRL, NPTN, RAB14* and *TDRP* as the top-ranking genes, linked to centrosome, synaptic-adhesion and vesicle-trafficking processes plausibly relevant to the neuroplastic remodelling of the postpartum brain, however this link remains speculative (46–52).

The gene-set analysis of the PPD_unique_ GWAS showed significant enrichment for TNF and dead receptor signalling pathways. This is consistent with a role for immune dysregulation in PPD, including the postpartum shift in proinflammatory cytokine activity (IL-1β, IL-6, TNF) and its links to apoptosis, RIPK1-mediated necroptosis, and neuroinflammation (53–57). At the same time the role of TNF signalling and cytokines is also well established in MDD (58) raising the question why we only observe enrichment for PPD. Considering the different tissue expression profiles (MDD_shared_ being more associated with CNS expression and PPD with more peripheral tissues), we speculate that PPD may have larger involvement in systematic immune and cell-death mechanisms engaged during the peripartum period compared to potentially more neural-specific inflammation pathways in MDD.

We next validated the PPD_unique_ genetic component by constructing a PGS for this factor. We examined whether this PGS was associated with depressive symptoms across the perinatal period independent of genetic predisposition for the general MDD_shared_ genetic component. In addition, we compared these models with the PPD and MDD PGSs constructed from the original GWAS summary statistics.

We observed that the PPD_unique_ PGS predicted depressive symptoms across the perinatal period on top of variance explained by the general MDD_shared_ factor indicating, that the genetic liability unique to the perinatal period can be distinguished from the broader genetic risk underlying MDD. Interestingly, the magnitude of the PPD_unique_ effect estimates relative to the MDD_shared_ effect is consistent with our – and previous – genome-wide estimates. Overall, the PPD_unique_ PGS explained approximately 50% of the effect size attributed to the MDD_shared_ PGS, closely matching the twin study estimates suggesting that one third of the genetic liability is unique to perinatal depression (9), as well as the proportion of the causal SNPs obtained using MiXeR. Next, we adapted the model to allow for PGS effects to differ between timepoints. Depressive symptoms showed a nonlinear trajectory across the perinatal period with predicted depressive symptom levels increasing from pregnancy to six months postpartum before declining by 36 months postpartum. This trajectory is consistent with the well-established temporal pattern of perinatal depression, in which symptom burden peaks during the early postpartum period (59). Higher genetic predisposition for MDD_shared_ and PPD_unique_ did not fundamentally alter this trajectory, both independently predicted higher depressive symptoms from pregnancy to month 6, but not at month 36. The effects of PPD_unique_ were especially pronounced during pregnancy, reaching approximately 70% of the MDD_shared_ effect size. This suggests that the contribution of the PPD_unique_ genetic component may be relatively stronger during the pregnancy than at other stages of the perinatal period. This is also reflected in comparison with the PGS based on the original GWAS summary statistics. While both gSEM and original GWAS-derived PGS generally showed similar predictive performance, PPD_unique_ showed better prediction during pregnancy, suggesting that a priori disentanglement of unique PPD effects with gSEM is a viable strategy to obtain more precise prenatal genetic associations. None of the tested PGSs predicted higher depressive symptoms at month 36 compared with the perinatal period. This may suggest a role for environmental factors in symptom reduction, with genetic predisposition showing limited association with depressive symptom trajectories by three years postpartum.

### Strength and Limitations

Our study has several strengths. First, we applied complementary bioinformatics methods (MiXeR, LDSC, and gSEM) to investigate shared and unique genetic architectures of PPD and MDD. Second, we used female specific GWAS summary statistics, reducing potential sex related bias and therefore providing better contrast for pregnancy-specific effects. Third, we developed and evaluated a perinatal specific PGS longitudinally across pregnancy, 2 and 6 months postpartum, and 3 years after birth, enabling assessment of depressive symptom trajectories and differentiation between pre- and postnatal onsets.

Several limitations apply to this study. First, PGSs derived from postpartum GWASs were applied to prenatal outcomes, potentially diluting pregnancy-specific genetic signals. Larger GWASs with distinct prenatal and postpartum phenotypes are needed. Second, the lower heritability of the PPD_unique_ factor requires cautious interpretation of functional enrichment and pathway findings, pending replication. Finally, the identification of male reproductive genes, such as PMFBP1, within the MDD_shared_ component may reflect shared reproductive biology or pleiotropy but could represent a false positive finding requiring independent validation.

## Conclusion

Our findings indicate that the genetic architecture of PND is to a large degree shared with MDD, while also containing distinct genetic and biological components. These results support partial genetic independence of PND and MDD, indicating that genetic risk models based solely on MDD may not fully capture susceptibility to PND. This highlights the need to incorporate PND-specific genetic signals in future risk prediction efforts, which may ultimately improve identification of women at elevated risk and inform targeted prevention and early intervention strategies.

## Data Availability

The individual-level data from the Generation R study will not be shared publicly due to privacy regulations and legal reasons. The GWAS summary statistics for MDDshared and PPDunique, and the polygenic score (PGS) weights for PPD, MDD in female, MDDshared, and PPDunique, are available to reviewers upon request (doi:10.5281/zenodo.24278535). After publication the summary statistics and PGS weights will be available publicly at the Zendo repository. All the codes and scripts used in this study are available at (GitHub page).

## Acknowledgments

The Generation R Study is conducted by the Erasmus Medical Center in close collaboration with the Faculty of Social Sciences of the Erasmus University Rotterdam, the Municipal Health Service Rotterdam area, the Rotterdam Homecare Foundation, and the Stichting Trombosedienst & Artsenlaboratorium Rijnmond (STAR-MDC), Rotterdam. We gratefully acknowledge the contribution of children and parents, general practitioners, hospitals, midwives and pharmacies in Rotterdam. The generation and management of GWAS genotype data for the Generation R Study was done at the Human Genomics Facility, HuGe-F, housed within the Laboratory for Population Genomics of the Department of Internal Medicine at Erasmus MC. Genetic Laboratory of the Department of Internal Medicine, Erasmus MC, The Netherlands. We thank Zahra Alawi, Marijn Verkerk, Dr. Katerina Trajanoska, Costanza Vallerga, Samuel Gathan, Dr. Carolina Medina-Gomez, Dr. Linda Broer and Jard de Vries for their help in creating, managing and quality control (QC) the GWAS database.

## Author contributions

M.S.,A.N,C.C drafted this article. All authors critically reviewed and revised this manuscript. M.S, A.N,C.C and M.H conceptualized this study. M.S, A.N and C.C contributed to the methodology used in this study. M.S and A.H contributed to formal analyses in this study. A.N. supervised the study. All authors gave the final approval of the current version of this article.

## Data and code availability

The individual-level data from Generation R study will not be shared publicly due to privacy regulations and legal reasons. The GWAS summary statistics for MDD_shared_ and PPD_unique_, and the polygenic score (PGS) weights for PPD, MDD in female, MDD_shared_ and PPD_unique_, are available to reviewers upon request (doi:10.5281/zenodo.24278535). After publication the summary statistics and PGS weights will be available publicly at Zendo repository. All the codes and scripts used in this study are available at (<u>GitHub page</u>).

