## supplementary text for "Perinatal Depression as a Distinct Genetic Entity: exploration of genetic architecture, pathways and polygenic prediction independent of major depression in females"

#### *Supplementary Contents*



- ***Supplementary methods and materials*** ... 3
- ***GWAS summary statistics*** ... 3
  - ***Functional mapping and annotation of genetic associations (FUMA)*** ... 3
  - ***Participants*** ... 3
  - ***Generation R genome data*** ... 4
  - ***Maternal depressive symptoms*** ... 5
- ***Supplementary results*** ... 5
  - ***Functional annotations and tissue expression*** ... 5
  - ***PGS predicting depressive symptoms across the whole perinatal period*** ... 6
  - ***Replication Analysis of the GWAS Lead Variant rs1176810*** ... 7
- ***Supplementary Table*** ... 8
  - **Table S1**. *Demographic characteristics of included mothers in Generation R* ... 8
- ***Supplementary figures*** ... 9
  - **Figure S1**. *Flow diagram of participant selection in the Generation R Study.* ... 9
  - **Figure S2**. *GTEx v8 tissue expression enrichment analysis for MDD shared and PPD unique genetic components.* ... 11

**Figure S3**. *Polygenic risk score effects on Perinatal depressive symptom trajectories of mothers from Generation R across longitudinal mixed models.* ........ 12

**Figure S4**. *Time varying effect of 12:68017195 genotype on perinatal depressive symptoms* ........ 13

### ***Supplementary methods and materials***

#### ***GWAS summary statistics***

We obtained the largest available GWAS summary statitistics of European ancestries of PPD ($N_{cases}$ =17,339, $N_{controls}$= 53,426) and $MDD_{female}$ ($N_{cases}$=130,471,$N_{controls}$=159,521) from the Psychiatric Genomics Consortium (1) and the NHGRI-EBI Catalog of human genome-wide association studies website (2). We applied an additional quality control (QC) process to the summary statistics, which removed variants with a minor allele frequency (MAF) less than 0.01, variants with heterogeneity $I^2$ more than 80%, and those absent in more than 60% of the maximum sample size.

#### ***Functional mapping and annotation of genetic associations (FUMA)***

We used FUMA SNP2GENE (3) to identify independent genome-wide significant lead SNPs and perform positional mapping of loci associated with the $PPD_{unique}$ vs $MDD_{shared}$ GWAS factors. Gene-based and competitive gene-set analyses were conducted in MAGMA (v1.10) using default FUMA settings and MSigDB (v7.0) with Curated and Gene Ontology as gene sets. Tissue-specific gene expression enrichment was assessed using GTEx v8 expression data across 53 tissues, conditioning on average expression across all tissues.

#### ***Participants***

GenR is a population based prospective birth cohort based in the municipality of Rotterdam, The Netherlands. In total, 9778 pregnant women with an expected delivery date between April 2002 and January 2006 living in Rotterdam were enrolled in the study. Extensive measurements were conducted in mothers, their partners and children. Measurements for mothers along with the partners were planned for early pregnancy (gestational age <18 weeks), mid-pregnancy (gestational age 18–25 weeks) and late pregnancy (gestational age >25 weeks). Inclusion criteria were availability of genetic data and at least one depression assessment. This project relies on GWAS summary statistics from mostly European ancestry populations and application of SBayesRC to highly admixed populations is limited. We therefore only selected mothers with European ancestry, with non-European ancestry defined as exceeding 4SD on any of the first four genetic components in relation to a HapMap CEU reference. In case of participating mothers having multiple pregnancies in the study, we randomly selected one pregnancy to include in the final dataset, with a final sample size of 4370 women included in this study. **Figure S1** and **Table S1** indicate the demographic characteristics of the mothers and pregnancies in GenR.

The study was conducted in line with the guidelines outlined in the World Medical Association Declaration of Helsinki. It was approved by the Medical Ethics Committee of Erasmus Medical Centre, Rotterdam, under approval numbers MEC 198.782/2001/31 (prenatal) and MEC 217.595/2002/202 (postnatal). Written informed consent was obtained from all participants.

##### ***Generation R genome data***

The mothers in the Generation R cohort were genotyped at two different timepoints using either the GSA-MD v2.0 or GSA-MD v3.0 genotyping arrays. The genomic data underwent quality control (QC) using PLINK software. Samples and variants with call rates below 97.5%, excess heterozygosity, deviations from Hardy-Weinberg equilibrium ($P<1 \times 10^{-5}$), or samples identified as sex mismatches or genetic duplicates were excluded. The genotype data was then imputed using the 1000 Genomes Phase III v5 reference panel. Additional QC steps (MAF > 0.1% and imputation quality > 80%) were applied for the final PLINK file (hard calls) used in PGS calculations. Further details regarding this process can be found in a previous publication (4).

To compute the PGSs, we applied SBayesRC, a PGS computation method that incorporates functional genomic annotations to enhance the prediction of complex traits. This results in four

PGSs calculated based on GWAS summary statistics of the original MDD GWAS for females, the PPD GWAS, as well as $PPD_{unique}$ and $MDD_{shared}$ GWAS factors. The pipeline used the functional annotation information from 8 million SNP from baseline model 2.2 along with the LD reference from UK Biobank using HapMap3 SNP list (European ancestry), as outlined in the official tutorial (5). After obtaining the PGS weights with SBayesRC, Plink was used to compute the PGS per individual (v2.0.0).

##### ***Maternal depressive symptoms***

Maternal depressive symptoms in GenR were assessed using mailed questionnaires administered at approximately 20 weeks of gestation, and at 2, 6, and 36 months postpartum. Depressive symptoms were measured with the Brief Symptom Inventory (BSI) (6), a self-report instrument with good reliability and validity. In the present study, the 6-item depression subscale of the BSI was used, which includes the following items: *feeling suicidal*, *feeling lonely*, *feeling down*, *having no interest in anything anymore*, *feelings of desperation about the future*, and *feeling worthless*. Each item was rated on a 5-point Likert scale ranging from 0 (*not at all*) to 4 (*extremely*). History of having depression before pregnancy was asked during the enrolment visit. The final variable was defined as yes and no.

#### ***Supplementary results***

##### ***Functional annotations and tissue expression***

The functional annotation of independent significant SNPs showed that $PPD_{unique}$ was only enriched in intergenic regions, but this finding did not reach statistical significance (enrichment = 2.15, $p = 0.21$). In contrast, $MDD_{shared}$ exhibited significant enrichment in non-coding RNA intronic regions (enrichment = 2.31, $p = 1.3 \times 10^{-118}$), intergenic regions (enrichment = 1.08, $p =$

$1.81 \times 10^{-5}$), intronic regions (enrichment = 0.51, $p = 2.4 \times 10^{-113}$) and exonic regions (enrichment =0.34, $p = 3.65 \times 10^{-5}$ ) (supplementary **Table S11,S12**).

PPD specific GWAS genes showed null to slight negative enrichment in all tested brain tissues and positive enrichment in prostate ($\beta = 0.0314$, SE = 0.0115, $p = 0.0032$), whole blood ($\beta = 0.0108$, SE = 0.0054, $p = 0.0229$), and pancreas ($\beta = 0.0137$, SE = 0.0081, $p = 0.0446$). However, none of these associations remained significant after FDR correction.

The tissue expression analysis showed that genes for $MDD_{shared}$ were significantly enriched after FDR correction in brain and pituitary tissues, with the strongest associations observed in the cerebellar hemisphere ($\beta = 0.0274$, SE = 0.0064, $p < 0.0001$) and the cerebellum ($\beta = 0.0264$, SE = 0.0066, $p < 0.0001$) (Fig 7, Table S16).

##### ***PGS predicting depressive symptoms across the whole perinatal period***

We computed a PGS for the shared MDD and PPD-specific factors estimated in the gSEM models and tested their predictive ability in the independent GenR cohort. We first tested the overall associations between PGS levels and depressive symptoms across all perinatal time points (Model 7). The $MDD_{shared}$ PGS was the strongest predictor of depressive symptoms ($\beta = 0.020$, SE=0.005, $p < 0.001$), and $PPD_{unique}$ PGS showed additionally a significant independent association approximately half that size ($\beta = 0.01$, SE=0.005, $p = 0.048$). For comparison, we also tested PGS based on the original GWAS statistics (Model 8). Here, the $MDD_{female}$ PGS was significantly association ($\beta = 0.023$,SE=0.005 $p < 0.001$) but the original PPD PGS was not ($\beta = 0.007$,SE=0.005 $p = 0.221$) (Fig S3).

##### ***Replication Analysis of the GWAS Lead Variant rs1176810***

As the gSEM of $PPD_{unique}$ identified a single genome-wide significant locus (rs1176810), we evaluated the association between rs1176810 dosage and prenatal depression scores using the same modelling strategy as in the PGS analyses. Models 1, 5, 9, 11, and 13 were fitted, replacing the PGS predictor(s) with rs1176810 genotype dosage. The effect allele (C) was coded additively (TT = 0, CT = 1, CC = 2). Analyses were performed in the overall maternal sample and separately among mothers with and without a history of depression.

Across all models and study groups, rs1176810 dosage was not significantly associated with depression scores, however in stratified analysis we observed that dosage × time reached significance at prenatal versus 6 months in women without a history of depression ($\beta = 0.025$, SE = 0.012, $p = 0.049$) **Table S21-S23**, **Figure S4**.

### ***Supplementary Table***

**Table S1**. *Demographic characteristics of included mothers in Generation R*

| Characteristic | Generation R mothers (n = 4370) |
| --- | --- |
| **Age, mean ± SD** | 30.5 ± 4.9 |
| **Education, years of education , mean ± SD** | 15 ±4 |
| **Prior History of Depression (yes), n(%)** | 793 (18%) |
| **Depression BSI score (Pre-pregnancy) , mean ± SD** | 0.19 ± 0.43 |
| **Depression BSI score (2 months postpartum) , mean ± SD** | 0.18 ± 0.40 |
| **Depression BSI score (6 months postpartum), mean ± SD** | 0.20± 0.44 |
| **Depression BSI score (36 months postpartum), mean ± SD** | 0.12 ± 0.29 |

### *Supplementary figures*

**Figure S1**. *Flow diagram of participant selection in the Generation R Study.*

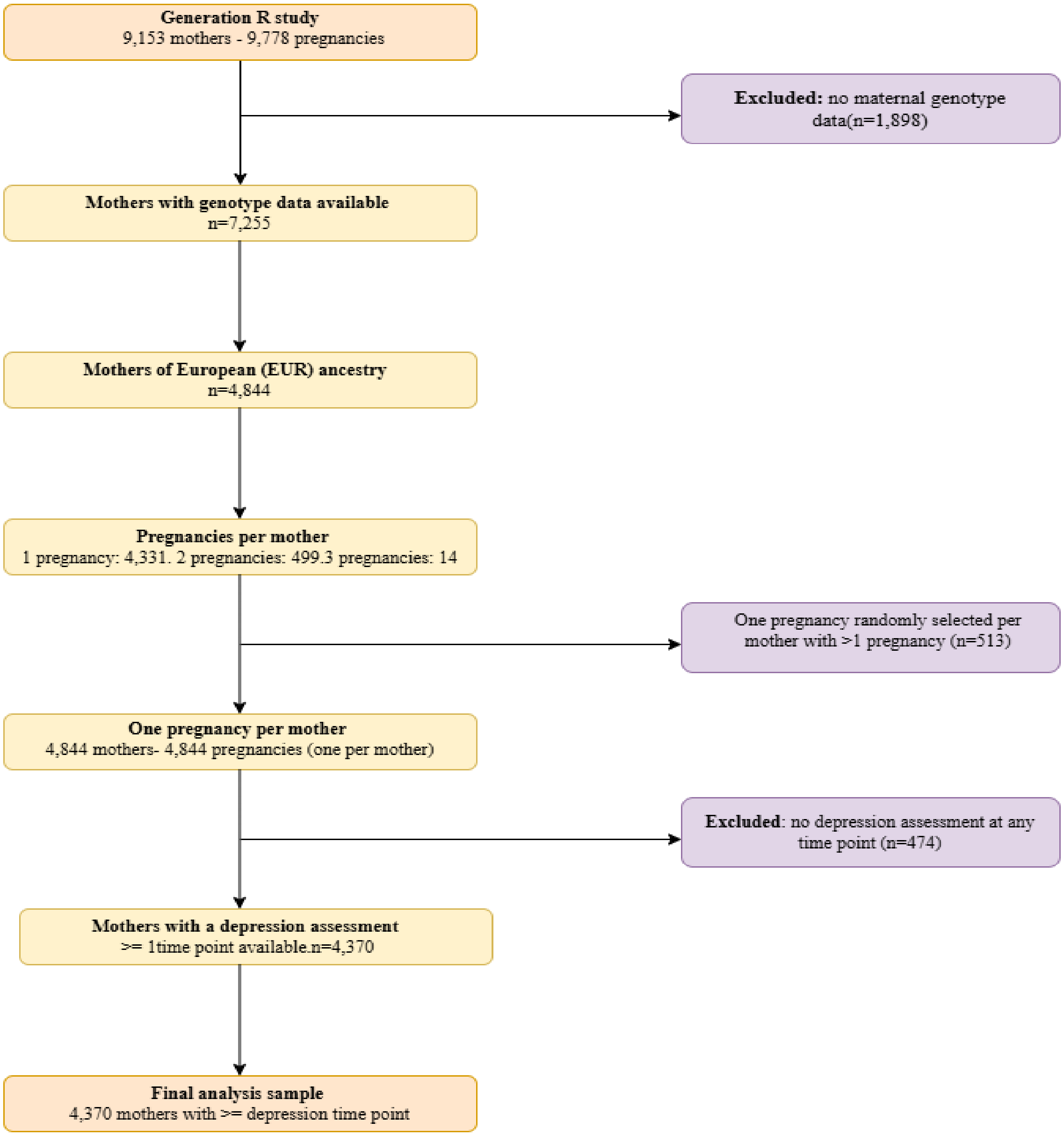

Of 9,153 mothers (9,778 pregnancies), 7,255 had genotype data available and 4,844 were of European ancestry. For mothers with more than one pregnancy ($n = 513$), one pregnancy was randomly selected, yielding a final analytic sample of 4,844 mothers (4,844 pregnancies).4370 mothers included in final analysis with at least one time point of depression assessment availability.

**Figure S2**. *GTEx v8 tissue expression enrichment analysis for MDD shared and PPD unique genetic components.*

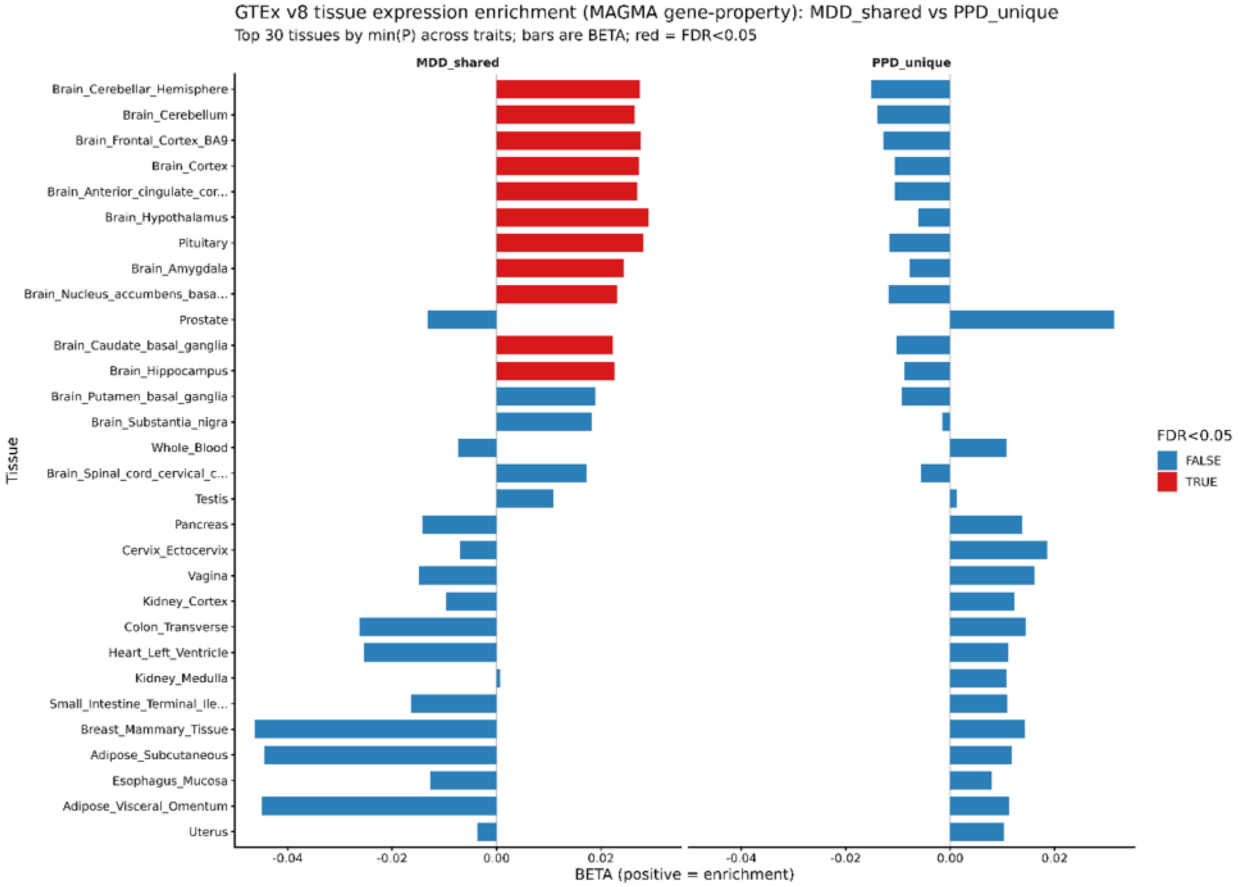


MAGMA gene-property analysis using GTEx v8 tissue-specific gene expression profiles, displaying the top 30 tissues ranked by minimum p-value across both traits. Bars represent the standardised effect size (BETA; positive values indicate enrichment), with red bars denoting tissues reaching FDR-corrected significance (P FDR < 0.05) and blue bars indicating non- FDR significant associations.

**Figure S3**. *Polygenic risk score effects on Perinatal depressive symptom trajectories of mothers from Generation R across longitudinal mixed models.*

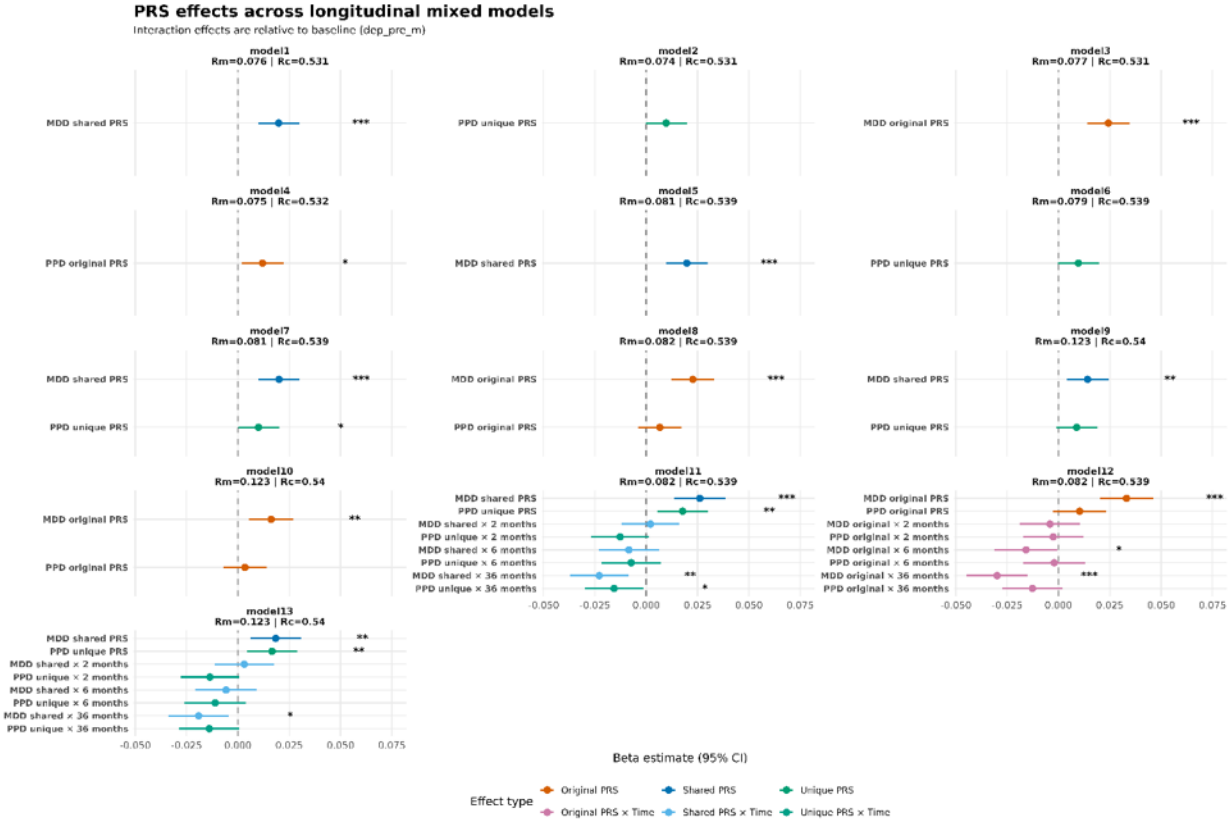


Forest plots displaying standardised beta estimates (95% confidence intervals) for polygenic risk score (PRS) main effects and PRS × Time interaction effects across 13 linear mixed models predicting depressive symptoms over the perinatal period. Models 1–4 represent single polygenic risk score (PRS) models. Models 5–6 include a single PRS (GSEM) and time. Models 7–8 include two PRSs and time. Models 9–10 additionally adjust for history of depression. Models 11–12 include two PRSs, time, and PRS × time interaction terms. Model 13 further adjusts for history of depression in addition to two PRSs, time, and PRS × time interactions. All interaction effects are expressed relative to the baseline assessment (depression during pregnancy). Marginal ($R^2m$) and conditional ($R^2c$) values are reported for each model. Dashed vertical lines indicate the null effect ($\beta = 0$). Significance levels are denoted as follows: *$\boldsymbol{P} < 0.05$; **$\boldsymbol{P} < 0.01$; ***$\boldsymbol{P} < 0.001$.

**Figure S4**. *Time varying effect of 12:68017195 genotype on perinatal depressive symptoms*

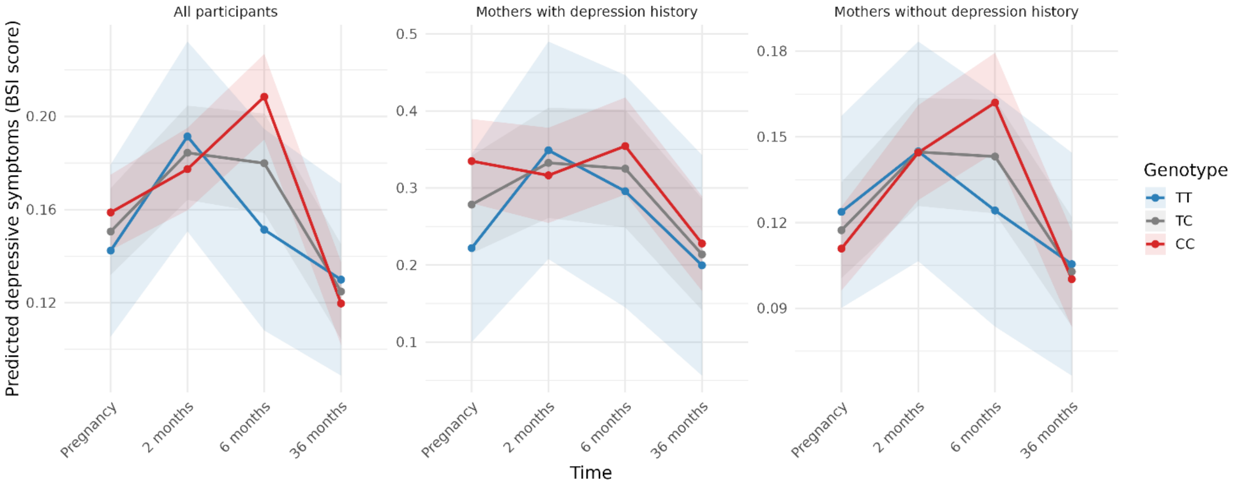



Predicted trajectories of depressive symptom scores (BSI) across four perinatal assessment points (pregnancy, 2 months, 6 months, and 36 months postpartum) derived from linear mixed models including genotype × time interaction terms. C represents as effect allele and T as reference allele. Significant dosage× time interaction was observed at 6months in mothers without history of depression with no baseline significant effect.

### Refrences
